# Disease Burden, Care Needs, and Healthcare Access Among Adults With Myalgic Encephalomyelitis/Chronic Fatigue Syndrome in Germany: A Nationwide Cross-Sectional Survey

**DOI:** 10.64898/2026.12.21.26370804

**Authors:** Alexander Dejaco, Sylvain Brouwer, Viktoria Kimmerling, Felix Steinkirchner, Christina Kaufmann, Stefanie Scheidt, Stephan Ringshandl, Peter Mross, Karsten Grote, Michael Gruber, Vasilios Margaritis, Elisabeth Schieffer

## Abstract

**Background:** Myalgic encephalomyelitis/chronic fatigue syndrome (ME/CFS) is a complex multisystemic disease associated with marked functional impairment, limited treatment options, and major challenges in diagnosis and care. Contemporary large-scale data on the real-world burden of ME/CFS in Germany remain limited. The aim of this work was therefore to characterize the clinical, socioeconomic, and healthcare-related burden of ME/CFS in Germany from the perspective of affected individuals.

**Methods:** We conducted a nationwide, cross-sectional, web-based survey between January and December 2025, collecting patient-reported data from adults residing in Germany with suspected or diagnosed ME/CFS. For primary analyses, participants were required to meet a questionnaire-based case definition incorporating the Canadian Consensus Criteria, the DePaul Symptom Questionnaire for Post-Exertional Malaise, and fatigue-related symptoms persisting for at least six months. The survey assessed sociodemographic and disease characteristics, functional impairment using the Bell Disability Scale, diagnostic pathways, healthcare access, employment, care dependency, and nutritional challenges.

**Results:** Of 2,245 questionnaire responses, 1,140 participants met all eligibility and case-definition criteria. The median age was 47 years (IQR 36-55), and the study population was predominantly female (80.7%). SARS-CoV-2 infection was the most frequently reported presumed disease trigger (42.8%). Median disease duration was 3.7 years (IQR 2.9-7.2), and median diagnostic delay was 1.67 years (IQR 0.91-3.46), with a longer delay among female than male participants (1.75 vs. 1.42 years; p=0.01). The median Bell score was 30 (IQR 20-40), with 35.1% reporting scores below 30. Illness-related reduction or cessation of employment was reported by 89.6%, and only 3.4% worked full-time. Assistance with basic activities of daily living was required by 43.3%, predominantly from informal caregivers, and 43.9% reported having been assigned an official care grade under the German long-term care insurance system. Insufficient nutritional status was reported by 11.8%. Although 94.8% reported access to a general practitioner, only 25.4% of these considered their physician familiar with ME/CFS.

**Conclusions:** Patient-reported data indicate substantial functional impairment, loss of work capacity, and dependence on formal and informal care among surveyed individuals with ME/CFS. The findings highlight the considerable burden on affected individuals, their families, and social support systems. Despite widespread access to primary care, limited perceived physician familiarity with ME/CFS and diagnostic delays suggest persistent gaps in healthcare provision. These findings underscore the need for disease-specific expertise, accessible healthcare structures, and appropriate long-term care and nutritional support.

## Introduction

Myalgic encephalomyelitis/chronic fatigue syndrome (ME/CFS) is a complex, multisystemic chronic illness affecting the central nervous system, immune system, energy metabolism, and cardiovascular system^1,2^. Its etiology remains incompletely understood. Numerous pathophysiological mechanisms have been proposed. The disease is commonly classified under the umbrella of post-acute infection syndromes (PAIS), with viral infections such as SARS-CoV-2^3,4,5^ and Epstein-Barr virus (EBV)^6^ frequently reported as triggers. Chronic fatigue, dysautonomia, and small fiber neuropathy have also been reported following vaccination^7,8^, while other potential triggers, including environmental exposures, have been described^9^. To date, no established disease-modifying treatment is available. Management is therefore symptom-oriented and individually tailored.

A defining feature of ME/CFS is post-exertional malaise (PEM), characterized by worsening of symptoms following physical, cognitive, or emotional exertion, with recovery times ranging from hours to weeks^10^. Disease severity varies widely. While mildly affected individuals may retain limited work capacity at the expense of social participation, moderate disease is often associated with substantial mobility restrictions and inability to work. Patients with severe or very severe ME/CFS are frequently homebound or bedbound, highly sensitive to sensory stimuli, and may be partially or fully dependent on long-term care^11^. Diagnosis relies primarily on clinical assessment using symptom-based criteria and the exclusion of alternative conditions, with patient-reported questionnaires serving as supportive tools^11^.

Prevalence estimates for ME/CFS vary substantially across case definitions, diagnostic approaches, populations, and regions. A 2020 meta-analysis reported a pooled prevalence of 0.89% using the Fukuda criteria, with prevalence approximately 1.5 to 2-times higher in women than men^12^. Estimates from European studies range from 0.1% to 2.2%^13^, while a UK-based study applying the Canadian Consensus Criteria (CCC) reported a prevalence of 0.11%^14^. In Germany, the Institute for Quality and Efficiency in Health Care (IQWiG) extrapolated prevalence estimates from pre-pandemic international studies to the German population, suggesting that approximately 70,000-220,000 adults were affected by ME/CFS before the SARS-CoV-2 pandemic^15^, whereas a more recent post-pandemic model-based estimate suggests a substantially higher number of affected individuals^16^.

Survey-based studies have documented the substantial socioeconomic burden associated with ME/CFS, including reduced employment and loss of income^17,18,19^. However, differences in healthcare systems, case definitions, and study methodologies limit cross-country comparability and highlight the need for contemporary, context-specific data^20^.

Previous investigations have identified substantial barriers to adequate medical care for individuals with ME/CFS, including limited access to specialized services, and prolonged diagnostic pathways, and unsatisfactory healthcare experiences^21,22,23^. These studies provide important insights into healthcare utilization and patient experiences. Further characterization of functional limitations, care needs, and socioeconomic consequences may complement this evidence and contribute to a broader understanding of the burden of ME/CFS.

The aim of the present study was therefore to characterize the clinical, socioeconomic, and healthcare-related burden of ME/CFS among individuals in Germany using patient-reported data from a nationwide online survey. Specifically, we examined (i) disease characteristics, functional impairment, and nutritional difficulties, (ii) illness-related work impairment and care dependency, and (iii) access to healthcare and pathways to diagnosis.

## Methods

This cross-sectional observational study analyzed responses to an online questionnaire collected between January and December 2025. The present work is part of the overarching MIRACLE trial, funded by the German Federal Ministry of Education and Research (01EJ2412B), and registered in the German Clinical Trials Register (DRKS00035953). Before accessing the questionnaire, participants were presented with detailed study and data protection information and provided consent. This work was approved by the Ethics Committee of the University of Regensburg (24-3983-101) prior to initiation. The study was reported in accordance with the Strengthening the Reporting of Observational Studies in Epidemiology (STROBE) guidelines for cross-sectional studies.

### Survey distribution and cohort

The survey was distributed primarily through national ME/CFS patient organizations, support groups, associations and advocacy networks, which were asked to disseminate an informational booklet and the survey link within their communities starting in January 2025. Recruitment of the overarching trial is planned to continue until January 2027. The present analysis covers responses collected through December 2025. The study was also promoted via university websites as well as social media channels.

Participants accessed the survey via a public web link. After reviewing the study information and data protection statement, participants provided electronic informed consent before proceeding to the questionnaire. Participation was voluntary, and the survey could be discontinued at any point and continued later.

Eligibility was assessed in three stages. First, participants were instructed to complete the questionnaire only if they were adults (aged ≥18 years), resided in Germany, and considered themselves to have ME/CFS, regardless of formal diagnostic status. Respondents who fulfilled these criteria and completed the questionnaire in full were considered for further screening. Second, participants reporting active malignancy, active human immunodeficiency virus (HIV) infection or hepatitis, Guillain-Barré syndrome, multiple sclerosis, or myasthenia gravis were excluded. Third, the analytical ME/CFS cohort was defined using the following questionnaire-based criteria: (1) CCC^24^, (2) DePaul Symptom Questionnaire for Post-Exertional Malaise (DSQ-PEM) criteria with PEM lasting ≥14 hours^10^, and (3) persistence of fatigue-related symptoms for at least six months. The questionnaire-based case definition was similar to that previously described^21^, although in the present study the CCC were assessed directly using dedicated questionnaire items rather than inferred from DSQ-SF responses.

### Questionnaire structure and contents

The German-language web survey included questions covering four main domains: (i) sociodemographic characteristics (age, gender, height, weight, postal district, employment status, educational level, household composition, and care situation); (ii) medical history, including time of illness onset and diagnosis, diagnosing provider, presumed disease triggers, vaccination history, comorbidities; (iii) ME/CFS-related symptoms and functional impairment, assessed with the CCC, DSQ-PEM, the 14-item DePaul Symptom Questionnaire Short Form (DSQ-SF)^25^, and the Bell Disability Scale (0-100; higher scores indicate better function)^26^; (iv) healthcare utilization, dietary patterns, nutritional status, and care needs (official care grades *Pflegegrad* under the German long-term care insurance system range from 1 to 5, with higher grades indicating greater impairment of independence and abilities), including perceived physician familiarity with ME/CFS, and whether the treating physician had considered off-label treatment options. For the Bell scale, participants reported their current status and retrospectively estimated their status 6, 12, and 24 months earlier. Duration measures were calculated based on the reported dates and, where applicable, the survey completion date.

### Data management and statistical analyses

Questionnaires were designed and study data were collected and managed using REDCap 15.5.24 hosted at Philipps-University Marburg^27^. Descriptive statistics were used to report the overall cohort and subgroups. Analyses were based on valid responses for the respective items. Responses with missing, implausible, or inconsistent information (e.g. diagnosis date preceding reported disease onset) were excluded from the respective analyses.

Categorical variables were summarized using frequencies and percentages, and continuous variables using means and standard deviations or medians and interquartile ranges (IQRs), as appropriate. Percentages may not sum to 100.0% due to rounding. Disease duration was calculated as the interval between reported symptom onset and survey completion. Diagnostic delay was calculated as the interval between reported symptom onset and diagnosis among participants with valid onset and diagnosis dates. The distribution of observed diagnostic intervals was visualized using an empirical cumulative distribution function. Distributions of continuous variables were assessed by visual inspection of histograms and Shapiro-Wilk tests. In exploratory analyses, Bell scores were compared across groups defined by gender (female, male, diverse), age (18-29, 30-39, 40-49, 50-59, ≥60 years), body mass index (BMI; <18.5, 18.5 to <25, 25 to <30, ≥30 kg/m²), presumed trigger (SARS-CoV-2 infection, SARS-CoV-2 vaccination, Epstein-Barr virus infection, unspecified infection, other, no apparent trigger) and disease duration (<2, 2 to <4, 4 to <6, ≥6 years). As the Bell score is ordinal, Kruskal-Wallis tests were used, with pairwise Mann-Whitney U tests and Holm correction for post hoc comparisons. P values from the Kruskal-Wallis tests were adjusted across these five comparisons using the Benjamini-Hochberg procedure. Diagnostic delay was compared between female and male participants using the Mann-Whitney U test. Participants reporting “insufficient” nutritional status were compared with those reporting “good” or “adequate” nutritional status using Mann-Whitney U tests (age, BMI, Bell score) and Pearson’s chi-square test (dietary pattern, gender). P values were adjusted across these five comparisons using the Benjamini-Hochberg procedure. P values < 0.05, adjusted where applicable, were considered statistically significant. Retrospective analysis of Bell scores was restricted to participants with disease onset at least 24 months before survey completion and valid scores at all four assessment time points. Mean scores and corresponding standard deviations were calculated for each time point. Within-person changes were calculated by subtracting the retrospectively reported score 24 months before survey completion from the current score.

Data analysis was conducted with Python version 3.13.2 with pandas for data management and descriptive statistics, SciPy version 1.17.1 for statistical testing, and Matplotlib, seaborn, and Plotly for visualization.

## Results

A total of 2,245 questionnaire records were collected through the voluntary online survey between January and December 2025. After applying the initial eligibility criteria and excluding incomplete questionnaires, 1,584 records remained. Following the predefined comorbidity exclusions, 1,556 participants remained for case-definition screening (**Figure 1**). Of these, 1,140 met the study ME/CFS case definition and constituted the primary analytical cohort.

**Figure 1:**
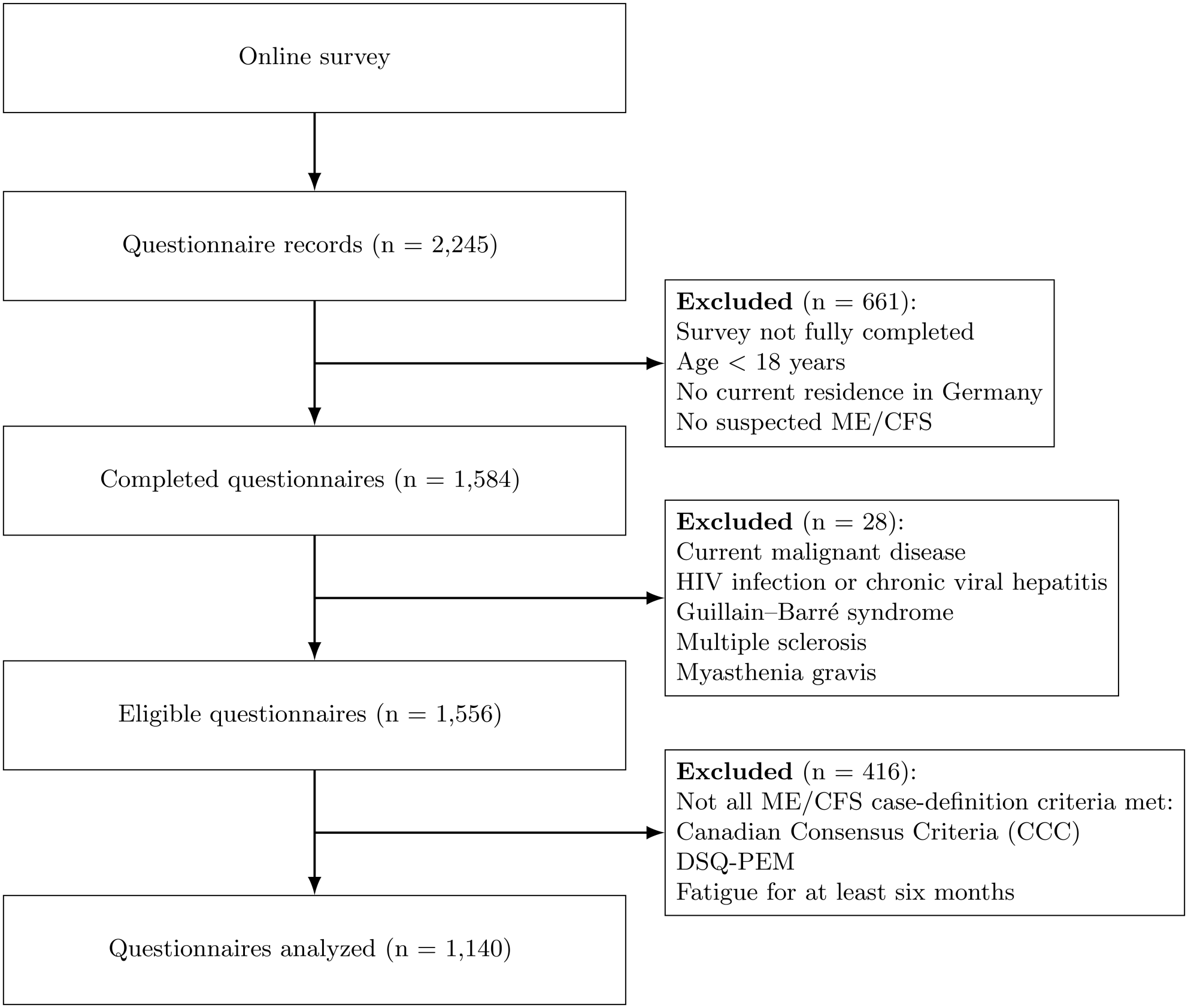
Study population selection and stepwise application of eligibility, exclusion, and ME/CFS case-definition criteria. ME/CFS, myalgic encephalomyelitis/chronic fatigue syndrome; HIV, human immunodeficiency virus; CCC, Canadian Consensus Criteria; DSQ-PEM, DePaul Symptom Questionnaire for Post-Exertional Malaise.

### Sociodemographic characteristics

Among the 1,140 included participants, the median age was 47 years (IQR 36-55), and the median body mass index (BMI) was 24.2 kg/m² (IQR 21.2-28.7). A total of 80.7% (n=920) reported identifying as female, 18.3% (n=209) as male, and 1% (n=11) as diverse (**Figure 2**).

**Figure 2:**
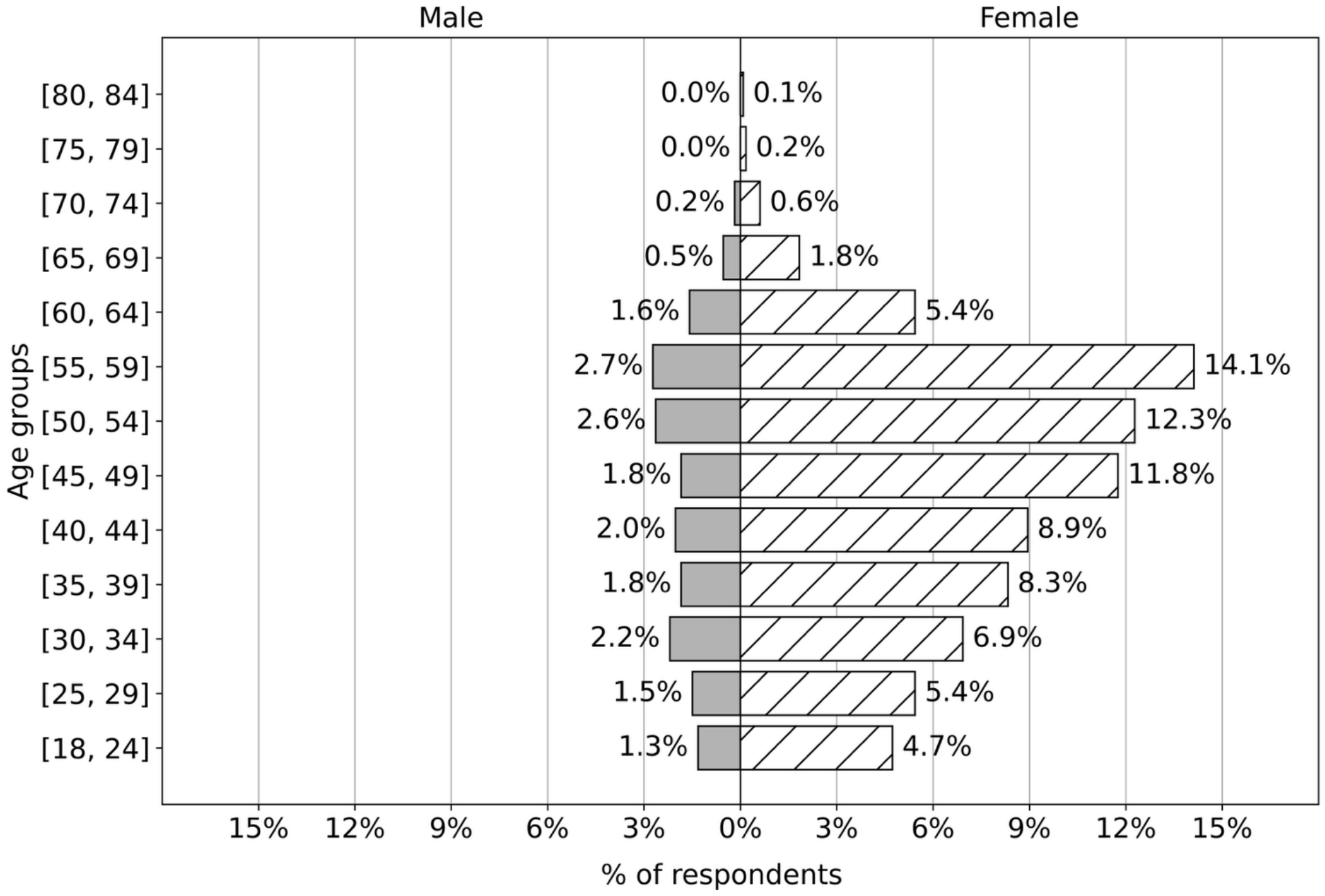
Age and gender distribution of participants displayed as a population pyramid (n=1,129). Participants identifying as diverse (n=11) are not shown.

### Diagnostic status and diagnostic delay

Among the 1,140 participants meeting the predefined ME/CFS case definition, 85.8% (n=978) reported having received a formal diagnosis, 10.5% (n=120) reported a physician-documented suspicion, 3.3% (n=38) reported no formal diagnosis, and 0.4% (n=4) were uncertain regarding their diagnostic status. Among the 978 participants reporting a formal diagnosis, 43.3% (n=423) had been diagnosed by a specialist physician other than a general practitioner (GP), 35.5% (n=347) at a clinic, and 21.3% (n=208) by a GP.

Among the 416 participants who did not meet the study case definition, 73.3% (n=305) reported a formal diagnosis of ME/CFS, 19.2% (n=80) reported a suspected diagnosis, 6.5% (n=27) indicated no diagnosis, and 1.0% (n=4) were uncertain about their diagnostic status. Within this subgroup, reasons for exclusion overlapped: 303 failed to fulfill the CCC, 179 did not meet the DSQ-PEM criterion, and 23 had not experienced fatigue for the required six months. Overall, 87 participants failed to meet multiple case-definition criteria.

The median disease duration at the time of survey completion was 3.7 years (IQR 2.9-7.2; n=1,064). The median time from symptom onset to formal diagnosis was 1.67 years (IQR 0.91-3.46; n=891). The differing sample sizes reflect the availability of valid reported onset and diagnosis dates (**Figure 3**). Among participants included in the diagnostic interval analysis, 29.6% (n=264/891) reported a diagnosis within the first year after symptom onset and 57.2% (n=510/891) within two years. By ten years, 91.4% had been diagnosed, whereas 8.6% reported diagnosis after more than a decade. The median diagnostic interval was longer among females, with a median delay of 1.75 years compared to 1.42 years for males (p=0.01).

**Figure 3.**
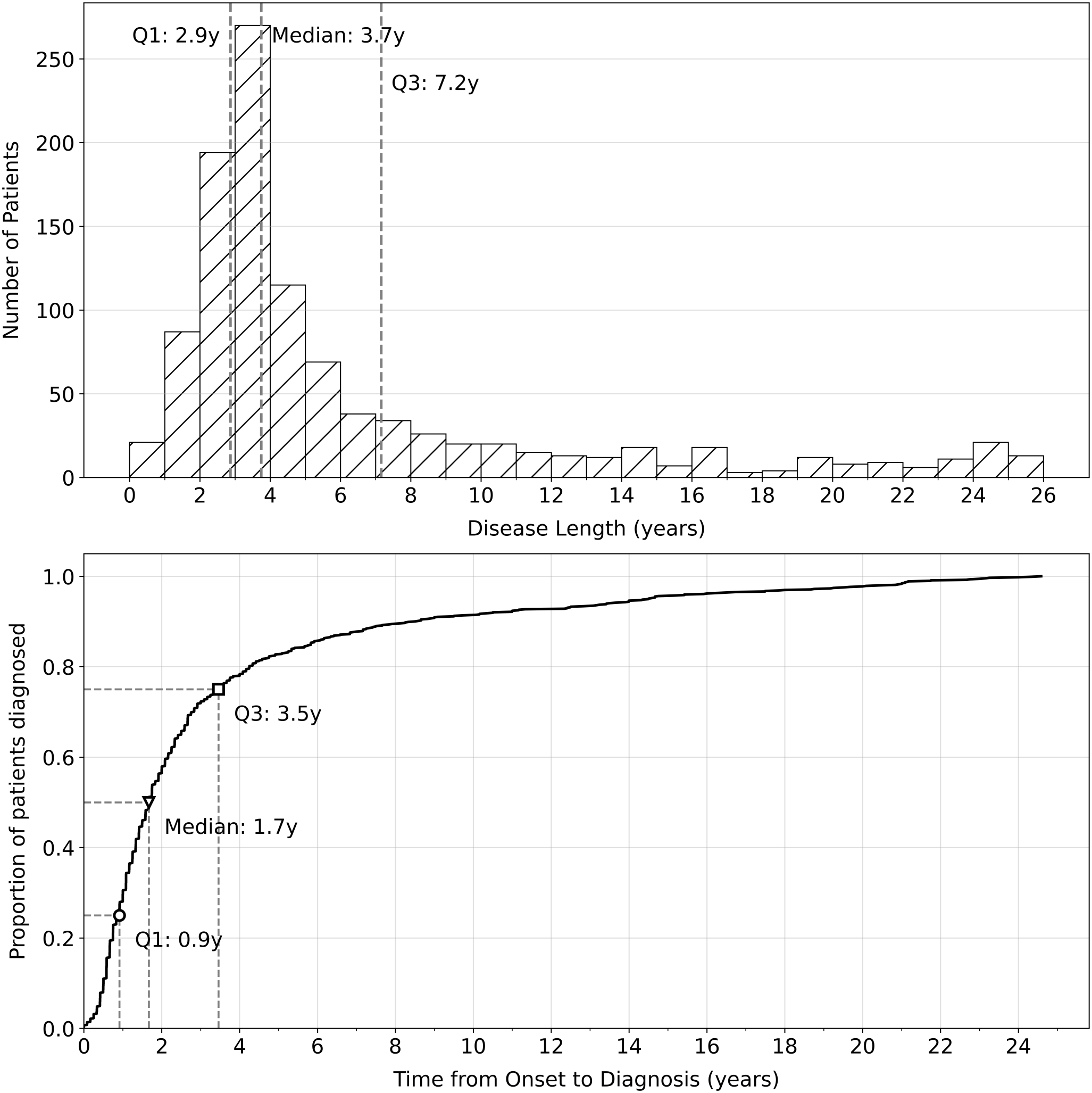
Disease duration and time from symptom onset to Myalgic Encephalomyelitis/Chronic Fatigue Syndrome diagnosis. (Top) Histogram of disease duration at survey completion (n=1,064). (Bottom) Cumulative distribution function of time from symptom onset to diagnosis among participants with available valid formal diagnosis dates (n=891). Both panels required month and year of symptom onset dates to be available. The bottom panel additionally excludes records with missing month or year of diagnosis, diagnoses before the year 2000, diagnosis dates preceding symptom onset.

### Presumed disease triggers

SARS-CoV-2 infection was the most frequently reported presumed disease trigger, reported by 42.8% of participants (n=488). Within this group, 83.6% (n=408) reported that the infection had been confirmed while the remaining participants reported a suspected infection. Other presumed triggers were unspecified infections (17.0%; n=194), EBV infection (12.3%; n=140, 59.3% reported confirmation), SARS-CoV-2 vaccination (10.7%; n=122), and other triggers (10.6%; n=121). No apparent trigger was reported by 6.6% of participants (n=75).

### Comorbidities

At least one comorbidity from the predefined categories was reported by 76.8% of participants (n=876). Allergies and intolerances were the most frequently reported category, affecting 49.3% (n=562). The distribution of comorbidity categories is provided in **Table 1**.

**Table 1:** Reported comorbidity categories among study participants (n=1,140).

| **Comorbid category** | **Participants, n (%)** |
|---|---|
| Allergies and intolerances | 562 (49.3) |
| Neurological disorders | 312 (27.4) |
| Other conditions | 312 (27.4) |
| Cardiovascular disorders | 255 (22.4) |
| Autoimmune disorders | 233 (20.4) |
| Infectious diseases | 222 (19.5) |
| Intestinal disorders | 220 (19.3) |
| Pulmonary disorders | 217 (19.0) |
| Dermatologic disorders | 198 (17.4) |
| Joint disorders | 175 (15.4) |
| Metabolic disorders | 158 (13.9) |
| Past cervical spine injury | 157 (13.8) |
| Hematologic disorders | 87 (7.6) |

*Note:* Multiple responses were permitted. Percentages are based on the full cohort.

### Disease severity

The median Bell score in the study cohort was 30 (IQR 20-40), with 35.1% of participants (n=400) reporting scores below 30. Lower mean Bell scores were reported for more recent time points over the two-year retrospective assessment (**Figure 4**). Bell scores did not differ significantly according to gender (p=0.61), age (p=0.26), presumed disease trigger (p=0.93), or disease duration (p=0.52). In contrast, Bell scores differed across BMI categories (p<0.001), with lower scores among underweight participants.

**Figure 4:**
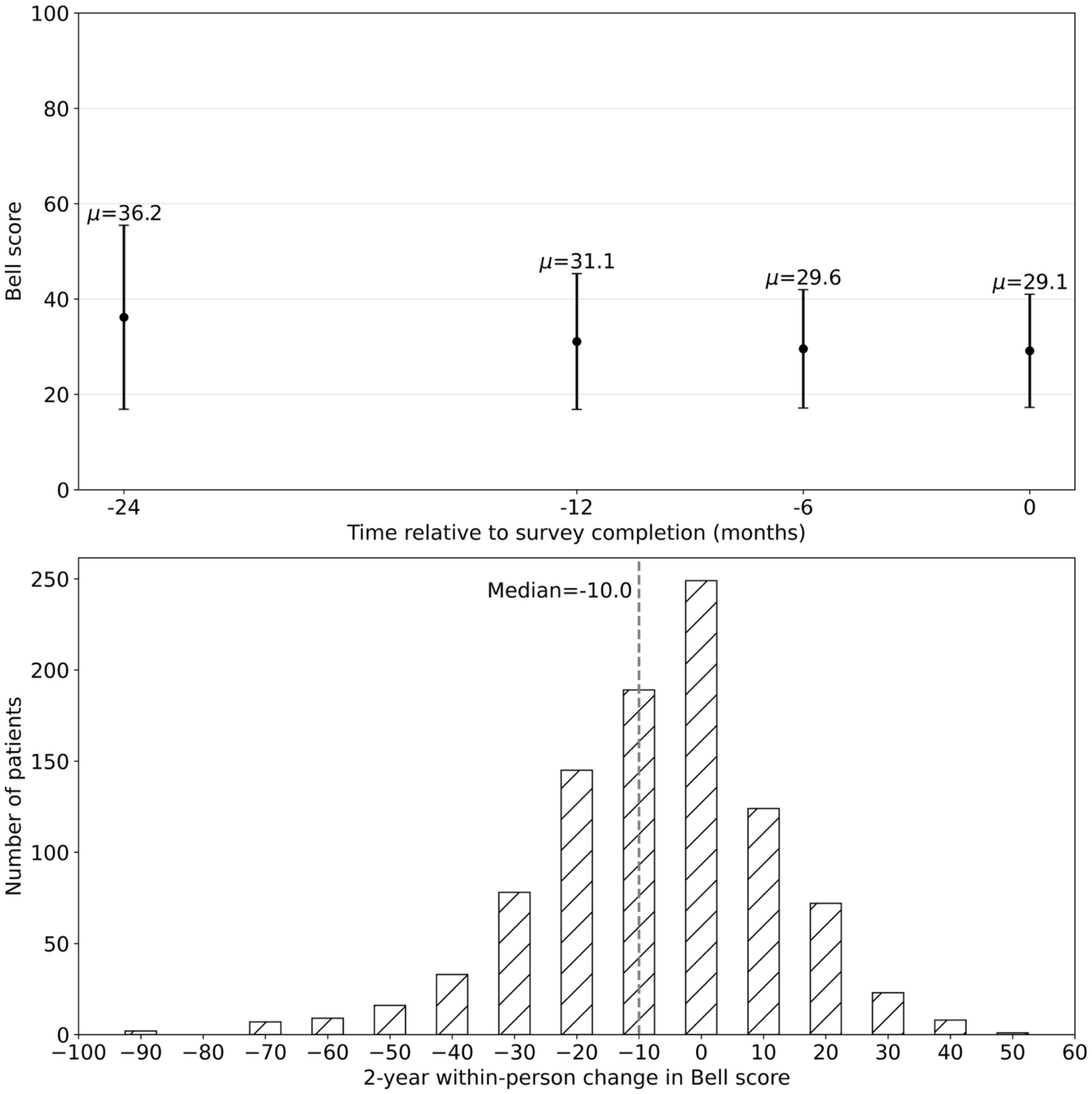
Bell Disability Scale scores and within-person changes over the preceding two years. (Top) Mean scores with ±1 standard deviation intervals at survey completion and 6, 12, and 24 months prior to completion of the questionnaire. (Bottom) Distribution of within-person changes from 24 months before survey completion (current minus historical score). Negative values indicate lower reported functional capacity. Both subfigures include the same 956 participants with valid data at all four time points and disease onset at least 24 months before survey completion. All scores were collected at a single survey assessment, and historical scores were retrospectively recalled.

### Healthcare and socioeconomic factors

Access to a GP was reported by 94.8% of participants (n=1,081). Among these, 25.4% (n=275) reported that their GP was familiar with ME/CFS, while 73.7% (n=797) indicated that their GP made an effort to understand the disease. Additionally, 35.9% (n=388) stated that their GP prescribed off-label medication for ME/CFS. Of the 1,140 participants, 43.3% (n=494) reported requiring assistance with basic activities of daily living. Among this subgroup, the predominant providers of support were partners (50.4%; n=249), mothers (35.4%; n=175), friends (32.0%; n=158), and professional home care services (26.9%; n=133). Multiple selections were permitted.

Regarding living arrangements, 56.0% of participants (n=638) reported living with a spouse or partner, while 24.3% (n=277) lived alone. Additionally, 15.4% (n=175) reported living with children and 13.9% (n=159) with their parents. In addition, 0.2% (n=2) reported living in residential care facilities. Regarding employment status, 89.6% of participants (n=1,022) reported having reduced or discontinued employment due to their illness. Of the total cohort, 80.8% (n=921) reported not working due to their illness (**Table 2**).

**Table 2:** Employment status of study participants (n=1,140).

| **Employment status** | **Participants, n (%)** |
|---|---|
| Working full-time | 39 (3.4) |
| Working part-time, total | 127 (11.1) |
| Due to illness | 101 (79.5)<sup>a</sup> |
| Other reasons | 26 (20.5)<sup>a</sup> |
| Not working, total | 963 (84.5) |
| Due to illness | 921 (95.6)<sup>b</sup> |
| Other reasons | 42 (4.4)<sup>b</sup> |
| Working, self-employed | 11 (1.0) |

*Note:* Percentages in the main categories are based on the full cohort (n=1,140). <sup>a</sup>Percentages are based on participants working part-time (n=127). <sup>b</sup>Percentages are based on participants not working (n=963).

Regarding long-term care needs, 43.9% of participants (n=500) reported having been assigned an official care grade, while an additional 4.8% (n=55) reported having an application pending. Among the 500 participants with an assigned care grade, 16.8% (n=84) reported grade 1, 43.6% (n=218) grade 2, 29.2% (n=146) grade 3, 7.6% (n=38) grade 4, and 2.8% (n=14) grade 5. Overall, 39.6% (n=198) were classified as grade 3 or higher.

### Nutrition

Most participants rated their nutritional status as “good” (56.7%; n=646) or generally “adequate” (31.5%, n=359). In contrast, 11.8% (n=135) rated their nutritional status as “insufficient”. Among those reporting insufficient nutrition, 75.6% (n=102) attributed their difficulties to impaired food intake or food intolerances. Dietary patterns differed significantly between participants reporting insufficient nutritional status and those reporting good or adequate nutritional status (p<0.001). The former group included higher proportions of vegetarians and vegans (25.2% vs. 20.0%) and participants following other diets (22.2% vs. 7.7%). Participants reporting insufficient nutritional status also had a lower median BMI (23.1 vs. 24.4 kg/m^2^; p=0.003) and lower median Bell scores (20 vs. 30; p<0.001). Differences in age (44 vs. 47 years; p=0.058), and the higher proportion of female participants (p=0.060) were not significant after adjustment of the p values (**Table 3**).

**Table 3:** Characteristics of participants according to self-reported nutritional status.

| **Characteristic** | **Full cohort<br>(n=1,140)** | **Good or adequate<br>(n=1,005)** | **Insufficient<br>(n=135)** |
|---|---|---|---|
| Median age, years | 47 | 47 | 44 |
| Female | 920 (80.7) | 805 (80.1) | 115 (85.2) |
| Male | 209 (18.3) | 192 (19.1) | 17 (12.6) |
| Diverse | 11 (1.0) | 8 (0.8) | 3 (2.2) |
| Median BMI, kg/m<sup>2</sup> | 24.2 | 24.4 | 23.1 |
| Median Bell score | 30 | 30 | 20 |
| Omnivore | 798 (70.0) | 727 (72.3) | 71 (52.6) |
| Vegetarian | 193 (16.9) | 165 (16.4) | 28 (20.7) |
| Other diet | 107 (9.4) | 77 (7.7) | 30 (22.2) |
| Vegan | 42 (3.7) | 36 (3.6) | 6 (4.4) |

*Note:* Values are n(%) unless otherwise indicated. Percentages are calculated within each column. BMI, body mass index.

Overall, 1.6% (n=18) reported being unable to feed themselves independently. Of these, four reported requiring nutritional support through enteral tube feeding or parenteral nutrition via a central venous catheter.

## Discussion

This nationwide online survey provides an integrated overview of the clinical, functional, and socioeconomic burden of ME/CFS among 1,140 adults in Germany meeting a predefined questionnaire-based case definition.

While previous investigations in Germany have primarily characterized healthcare experiences and barriers to adequate medical care^21,23^, the present study extends existing evidence by examining functional impairment, employment, formal and informal care dependency, and nutritional needs within a large contemporary cohort meeting a predefined questionnaire-based ME/CFS case definition. Particularly notable were substantial illness-related loss of work capacity, frequent dependence on informal and formally recognized care, and limited perceived physician familiarity with ME/CFS despite widespread access to primary care.

### Diagnosis and healthcare access

Although 94.8% of participants reported access to a GP, only 25.4% of those with access considered their GP familiar with ME/CFS. Nevertheless, approximately three quarters reported that their GP made an effort to understand the disease. The contrast between widespread access to primary care, limited perceived disease-specific expertise, and frequently reported efforts by physicians to understand ME/CFS suggests that improving access alone may be insufficient to address the healthcare needs of this population. Consistent with previous findings^21^, these results highlight the importance of strengthening ME/CFS expertise in primary care.

Among participants reporting a formal diagnosis, diagnoses had more frequently been established by a non-GP specialist physician or at a clinic rather than by a GP. While this pattern may reflect the concentration of disease-specific expertise in specialized settings, referral pathways and recruitment characteristics may also contribute, and the data do not establish whether the diagnosing physicians had ME/CFS-specific expertise. Notably, the German Federal Joint Committee (G-BA) guideline clearly identifies primary care as the usual point of entry for diagnostic assessment and coordination of care, with specialist involvement according to individual needs^28^. This approach is consistent with the European Network on Myalgic Encephalomyelitis/Chronic Fatigue Syndrome (EUROMENE) expert consensus, which advocates continuing primary care in partnership with specialist services, including provision adapted to the needs of severely affected individuals^29^. Together with the low reported familiarity of GPs with ME/CFS, these findings underscore the need to strengthen diagnostic and management competence in primary care alongside accessible specialist services for complex presentations and coordinated management.

Prolonged diagnostic delays have been documented in previous investigations, with average intervals from symptom onset to diagnosis of five to eight years reported across Germany, Austria, and Switzerland^30^. In our cohort, the median diagnostic delay was 1.67 years, although a substantial proportion of participants reported delays extending over several years. These findings must be interpreted in the context of the relatively short disease duration in our cohort and the large proportion of participants with disease onset in the context of the COVID-19 pandemic. Importantly, the analysis of diagnostic intervals does not capture the ongoing delays experienced by participants who had not yet received a formal diagnosis at the time of survey completion. Whether the observed diagnostic intervals reflect increasing awareness and improved recognition of ME/CFS therefore remains uncertain. Nevertheless, the findings highlight the continued need to improve diagnostic pathways.

Furthermore, female participants reported a median diagnostic delay approximately four months longer than males (1.75 vs. 1.42 years; p=0.01). This difference is modest in absolute terms, and should be interpreted cautiously given the exploratory nature of the analysis and potential confounding factors. Nevertheless, this finding warrants further investigation, particularly given the well-documented female predominance of ME/CFS^12,31^, with women representing 79.4% of individuals with a recorded ME/CFS diagnosis in a large English registry study^31^ and 80.7% of the present cohort. Potential explanations include differences in clinical presentation, healthcare access, referral pathways, and symptom recognition.

A further observation was the incomplete agreement between reported clinical diagnoses and fulfillment of the study’s operational case definition. Among the 1,283 eligible participants reporting a formal diagnosis, 305 (23.8%) did not meet the study criteria. This discrepancy may reflect differences in diagnostic frameworks, changes in symptom presentation over time, and variations in how diagnostic criteria are assessed. Importantly, it cannot establish whether individual clinical diagnoses were correct, because neither classification constitutes an independently verified clinical reference standard. Norwegian registry data have also demonstrated associations between socioeconomic characteristics and the likelihood of receiving an ME/CFS diagnosis in specialist healthcare^32^. Whether such associations reflect differences in disease occurrence, diagnostic recognition, or access to specialist assessment remains uncertain.

### Functional impairment, care dependency, and socioeconomic consequences

The functional burden in this cohort was substantial, with a median Bell score of 30 and 35.1% of participants reporting scores below 30, consistent with severe functional limitations and predominantly homebound status. This degree of impairment has implications for the organization of healthcare services, as conventional outpatient care may be difficult to access for individuals with restricted mobility and exertional intolerance. Previous research specifically targeting individuals with severe and very severe ME/CFS has documented substantial unmet healthcare and social support needs^33^, reinforcing the importance of accessible care, including home-based assessment where necessary.

Approximately 43% of participants reported requiring assistance with basic activities of daily living, and a similar proportion reported having been assigned a care grade within the German long-term care insurance system. The latter formally recognizes limitations in independence and determines eligibility for care-related benefits. Among participants with an assigned care grade, nearly 40% were classified as grade 3 or higher, indicating considerable care dependency. These findings highlight the relevance of

ME/CFS to long-term care provision, beyond its management as a medical condition. Assistance was most frequently provided by informal caregivers, particularly partners and mothers, whereas professional home care services were reported by only 26.9% of those requiring assistance. Norwegian registry data have identified reduced earnings and more frequent receipt of disability-related benefits among mothers and female partners of individuals with a recorded ME/CFS diagnosis compared with matched population controls^34^. Although our survey did not assess caregiver outcomes directly, the substantial reliance on family support suggests that the burden may extend considerably beyond the affected individuals themselves.

The consequences of functional impairment extend beyond limitations in everyday activities, with nearly 90% of participants reporting reduced or discontinued employment due to illness, indicating substantial restrictions in economic participation. Together with the considerable care dependency observed in our cohort, these findings illustrate how the burden of ME/CFS extends beyond restricted economic participation of affected individuals to increased demands on families and social support systems.

### Presumed disease triggers and prevalence estimates

SARS-CoV-2 infection was the most frequently reported presumed disease trigger. Its predominance must be interpreted in the context of widespread pandemic exposure and potential recruitment effects. Together, the three infection-related categories accounted for approximately 72% of participants, consistent with previous evidence linking ME/CFS to preceding infections^35,36^. A substantial subgroup of participants (10.7%) attributed disease onset to SARS-CoV-2 vaccination. These retrospectively reported associations cannot establish causality, and the lack of independent verification and exposure-specific population denominators precludes estimation of ME/CFS risk following different infections or vaccination. Nevertheless, given the potentially severe and long-lasting consequences of ME/CFS, reports of disease onset following vaccination warrant careful and systematic investigation, particularly as COVID-19 vaccination is intended to reduce the burden of both acute disease and its long-term sequelae^37^.

Recent model-based estimates of ME/CFS prevalence in Germany should be interpreted in light of their underlying assumptions. Notably, the model by Daniell et al. assumes 400,000 pre-existing cases at the beginning of 2020 and incorporates assumptions regarding disease progression and recovery¹⁶. Differences between earlier and more recent prevalence estimates can therefore not be attributed entirely to the COVID-19 pandemic. Consequently, considerable uncertainty remains regarding the actual number of affected individuals in Germany.

### Comorbidities and nutrition

Comorbid conditions were frequently reported, with allergies and intolerances being the most common category, alongside neurological, cardiovascular, and autoimmune conditions. While these findings indicate additional health problems that may need to be considered in clinical management, the broad, self-reported categories and absence of a comparison group do not permit conclusions regarding disease-specific excess morbidity or underlying mechanisms.

Nutritional difficulties were another relevant finding. Overall, 11.8% of participants rated their nutritional status as insufficient, most frequently attributing this to difficulties with food intake or food intolerances. Lower Bell scores were observed both among underweight participants and among those reporting insufficient nutritional status. These findings suggest that nutritional difficulties may be particularly relevant among individuals with greater functional impairment, although the cross-sectional design precludes conclusions regarding the direction of these relationships. Moreover, 18 participants (1.6%) reported being unable to feed themselves independently, including four requiring enteral or parenteral nutritional support.

Taken together, these observations suggest that nutritional assessment and appropriate nutritional support should be considered integral components of the care of severely affected individuals with ME/CFS, rather than regarding nutritional difficulties solely as secondary consequences of functional impairment. Previous case reports have documented life-threatening malnutrition in individuals with very severe ME/CFS^38^, and current clinical guidance addresses the need for nutritional assessment and appropriate support in this population^11^. Although self-reported nutritional inadequacy does not establish a clinical diagnosis of malnutrition, the reported need for enteral or parenteral nutritional support illustrates the potential severity of these difficulties.

The relatively small number of patients reporting such severe limitations should be interpreted cautiously, as individuals with very severe ME/CFS may be particularly difficult to reach through healthcare and research networks and may be unable to complete online questionnaires. Consequently, this population may be systematically underrepresented, potentially leading to an underestimation of their care needs.

### Strengths and limitations

A major strength of this study is the large nationwide sample of adults meeting a predefined ME/CFS case definition incorporating the Canadian Consensus Criteria and assessment of post-exertional malaise. The survey combined standardized measures of symptom severity and functional impairment with detailed information on diagnostic pathways, healthcare access, employment, formal care dependency, informal caregiving, and nutrition. This allows several interconnected dimensions of disease burden to be examined within the same cohort.

Several limitations must be considered. Participation was voluntary, and recruitment primarily through patient organizations and online networks introduces selection bias. Individuals with greater disease awareness, persistent symptoms, or unmet healthcare needs may have been more likely to participate. Conversely, those with very severe illness may have been unable to complete the questionnaire, even with assistance, while individuals who had substantially improved may have disengaged from disease-specific networks. Restricting the analysis to completed questionnaires and participants meeting the operational case definition may further affect the composition of the cohort. The net direction and magnitude of these selection effects cannot be determined. Consequently, the findings cannot be considered representative of all individuals with ME/CFS in Germany, and the reported proportions should not be interpreted as population-based estimates.

All information was self-reported, including clinical diagnoses, presumed disease triggers, healthcare experiences, and care dependency, without independent verification against medical records. Furthermore, the questionnaire-based case definition does not replace a comprehensive clinical assessment. Diagnostic delay could only be evaluated among participants with sufficient information on symptom onset and diagnosis. Consequently, the observed distribution may not reflect delays experienced by the wider patient population. Historical Bell scores were assessed retrospectively at a single survey time point and are susceptible to recall bias. The lower reported functional scores at more recent time points therefore cannot establish a progressive disease course, particularly given the potential underrepresentation of individuals who have recovered or substantially improved. Subgroup comparisons were exploratory and potentially affected by confounding. Finally, the cross-sectional design and absence of an unaffected comparison group limit conclusions regarding causal relationships or the extent to which individual findings are specific to ME/CFS.

## Conclusion

This nationwide survey documents substantial functional impairment, loss of work capacity, and dependence on both informal caregiving and the German long-term care insurance system among survey participants meeting our operational ME/CFS case definition. Beyond the consequences for affected individuals, the findings suggest considerable demands on families and social support structures. Despite widespread access to primary care, participants reported limited perceived physician familiarity with ME/CFS and substantial delays in diagnosis. Together, these findings underscore the need to strengthen disease-specific competence in primary care, including attention to the long-term care and nutritional needs of severely affected individuals.

## Declarations

### Ethics approval

The study was approved by the Ethics Committee of the University of Regensburg (24-3983-101) before initiation. All participants provided consent before completing the questionnaire.

### Author contributions

A.D., M.G., E.S., K.G., and P.M. conceptualized the study. A.D., S.B., V.K., C.K., S.R., P.M., V.M., K.G., and E.S. developed the methodology. A.D., S.B., V.K., F.S., C.K., S.S., and E.S. conducted the investigation. A.D., S.B., S.R., F.S., C.K., V.K., and V.M. curated the data. A.D., S.B., S.R., P.M., and V.M. performed the formal analysis. A.D., S.B., and V.M. prepared the visualizations. A.D., V.M., S.B., and E.S. drafted the manuscript. A.D., S.B., V.K., K.G., F.S., S.S., S.R., M.G., C.K., V.M., P.M., and E.S. reviewed and edited the manuscript. A.D., P.M., M.G., K.G., and E.S. supervised the study and acquired funding. A.D. and E.S. coordinated the project administration. All authors read and approved the final manuscript.

### Data availability

The study database contains sensitive personal information and can therefore not be made available due to data protection regulations.

## Acknowledgments

The authors thank all members of the MIRACLE study team at both study sites for their contributions to this research. We are particularly grateful to the study participants who, despite the limitations imposed by their illness, devoted their time and often severely limited energy to participating in this study. We gratefully acknowledge the patient organizations involved in the MIRACLE study (CFS Regensburg, Fatigatio, Nicht Genesen, and Lost Voices) for their valuable contributions, including their advisory roles. We further thank Liegenddemo Regensburg, Liegenddemo Augsburg, and the German Society for ME/CFS (Deutsche Gesellschaft für ME/CFS) for their additional support, particularly in disseminating the survey.

## Supplementary material

N/A

